# Localisation of late-onset postprandial symptoms in body surface gastric mapping tests

**DOI:** 10.64898/2026.11.25.26368967

**Authors:** Chris Varghese, Gabriel Schamberg, Nicky Dachs, I-Hsuan Huang, Daphne Foong, Vincent Ho, Armen A Gharibans, Jan Tack, Greg O’Grady

**Author notes:** **Corresponding author** Professor Greg O’Grady, Department of Surgery, University of Auckland, Level 2 Building 507, Park Road Grafton, Auckland 1023, New Zealand.

## Abstract

**Background:** The Auckland Classification proposes that delayed-onset symptoms recorded during body surface gastric mapping (BSGM) may indicate an intestinal origin of gastroduodenal symptoms. We assessed the timing of these late-onset symptoms in relation to gastric food content.

**Methods:** Adults with gastroduodenal symptoms that underwent simultaneous BSGM with symptom tracking and gastric emptying testing via scintigraphy or ^13^C breath testing were included. Gastric retention trajectories were estimated for both tests. Emptying parameters and retention at peak symptom severity were compared between patients with and without late-onset symptom profiles and via generalized additive models.

**Key Results:** Among 191 patients (79.1% female; median age, 36 years; median body mass index, 23.7 kgm^-2^), 13 (6.8%) individuals exhibited 16 late-onset symptom profiles. Upper gut pain and stomach burning were most frequent (n=4 each). Gastric half-emptying times did not differ in those with late-onset symptoms (p=0.90). At peak symptom severity, median gastric retention was 3.4% (interquartile range, 1.5%–15.7%) for late-onset symptoms versus 56.8% (32.0%–78.9%) for other symptom patterns (p<0.001). This finding was consistent irrespective of the symptom that displayed the late-onset pattern. Late-onset symptoms were identified irrespective of the presence of delayed emptying or delayed BSGM meal responses.

**Conclusions & Inferences:** Late-onset symptoms recorded during BSGM generally peak after most of the meal has left the stomach, supporting an association with the intestinal phase of digestion. Temporal symptom patterns may therefore help localize symptom generation.

## Introduction

Chronic gastroduodenal symptoms afflict >10% of the global population,^1^ and can arise from heterogeneous causes. Localising specific underlying disease contributors is important for personalised therapy, yet remains challenging in practice.^2^ Whilst gastric causes are common, the small intestine can also play a contributing role.

Recently, the Auckland Classification was published by the International Body Surface Gastric Mapping (BSGM) Working Group,^3^ in which the ‘Delayed Onset Symptoms’ phenotype was endorsed to potentially indicate a small intestinal contribution to gastroduodenal symptoms. However, this phenotype is rare with few supporting studies, such that it received the lowest overall agreement across the expert-panel (78.7% vs >80% agreement across the other 5 phenotypes), warranting further validation.

A study of 284 patients with functional dyspepsia (FD) undergoing gastric emptying breath testing (GEBT) showed that fullness, bloating and belching symptoms tended to decrease as food transited to the intestine, whilst epigastric burning and pain often persisted, implying an intestinal contribution to these symptoms. These temporal symptom patterns therefore and offer a discriminating approach.^4^ This study underpins the hypothesis that when symptoms predominantly emerge late in the postprandial period, after the gastric meal response cycle is advanced,^5–7^ small intestinal causes more likely dominate.

This study specifically addresses this hypothesis, by evaluating late-onset symptom patterns captured by time-of-test symptom tracking at the time of BSGM in comparison to the proportion of a meal retained in the stomach on simultaneously gastric emptying testing (GET).

## Methods

This is a pooled analysis of two previous prospective cohort studies conducted in Leuven, Belgium (ethical approval: S65541), Western Sydney, Australia (ethical approval: H13541), and Auckland, New Zealand (ethical approval: AHREC123). This study is reported in accordance with the STROBE statement.^8^ All patients provided informed consent.

### Inclusion criteria

Adult patients aged ≥18 years with chronic gastroduodenal symptoms and negative upper gastrointestinal endoscopy undergoing GEBT or gastric emptying scintigraphy (GES), simultaneously with BSGM were eligible. Individuals with structural gastrointestinal disease, previous foregut surgery, cyclical vomiting syndrome, cannabinoid hyperemesis, or contraindications to BSGM were excluded. Healthy volunteers and participants that only had liquid gastric emptying tests were also excluded.

### Gastric emptying testing

GES images were acquired at 0, 1, 2, and 4 h after meal ingestion while patients were supine, with the % of solid food retained at each image manually abstracted from clinical radiology reports. A curve was fit to the measured % retained values from GET using a Siegel power exponential model, y = 1 − (1 − e^−kt^)^β^.^9^ This allowed standardized evaluation of % retained values, even when certain time points were missing % retained measurements. Thereafter, the T_1/2_ values and fitted % retained values were extracted. Of note, the fitted % retained values demonstrated excellent fit (see **Supplementary Results; Figure S1** and **S2**). For those that underwent GEBT, the ^13^C excretion measured during GEBT lags gastric emptying due to the tracer absorption, oxidisation, and exhalation time. To extract % retained from GEBT where only the emptying rate was available over time, a modified power-exponential model (derived by differentiating the Siegel power exponential model used in scintigraphy) and a gamma-variate model (typical decay shaped curve) were both fit via non-linear least-squares regression to the GEBT data as described by Ghoos et al.^10^ Of these two, the model that generated the lowest sum of squared errors was used to estimate % retained values. Individuals with poor model fit from available data were excluded from analysis (**Figure S3**).

### Body surface gastric mapping

BSGM was performed with the Gastric Alimetry® system (Alimetry Ltd, Auckland, New Zealand), and included time-of-test validated symptom capture at 15 min interval using an iPad App.^6,11,12^ BSGM recordings were performed simultaneously with GET with allowances for movement on and off the scintigraphy table for imaging or for breath testing samples at 15 min intervals. Otherwise, the standard protocol was used with a 30 min fasting baseline, 10 min meal (∼255 kcal 99mTc radiolabelled low-fat egg for GES or a pancake with 180 mL of water [11.2 g fat, 31.7 g carbo-hydrate, 8.4 g protein; 261 kcal total] or an egg with two slices of white toast and 180 mL of water [9.4 g fat, 34 g carbohydrate,11.5 g protein; 268 kcal total] for GEBT), and 4 h of postprandial recording. Meal responses are reliably generated by each of these meals, with differences in expected BSGM spectral metrics previously characterised.^13^ Early satiation was measured once at the time of meal completion, and nausea, bloating, upper gut pain, heartburn, stomach burn, and excessive fullness symptoms were measured every 15 min for the duration of the test on a 0-10 visual analogue scale. Patient reporting was augmented by validated pictograms, previously shown to improve reporting accuracy.^14^ Symptom profiles were tagged per the methods of Gharibans et al (summarised in **Table S1**).^15^ Patients were grouped on the basis of having one or more symptoms tagged with the late-onset profile. Meal response ratios describe the ratio of the amplitude in the last 2 postprandial hours compared to the first two on BSGM testing.^2^

### Statistical analysis

Data were analysed using Mann-Whitney U test for continuous variables and Fisher’s exact test for categorical variables. Emptying trajectories by the presence of late-onset symptoms was compared by linear mixed modelling. The shape of symptom curves over time were modelled using a generalized additive model with 3 knots to account for variable non-parametric symptom curve shapes.

## Results

Among 191 individuals (79.1% female, median BMI of 23.7 kgm^-2^, median age 36; IQR 25-54.5) 49 (25.7%) underwent simultaneous BSGM and GES, and 142 (74.3%) underwent simultaneous BSGM and GEBT (**Figure S3**).

Overall, 13 (6.8%) individuals had a total of 16 late-onset symptom profiles, with the most common late-onset symptoms were upper gut pain (n=4) and stomach burn (n=4), followed by bloating (n=3), heartburn (n=2), nausea (n=2), and excessive fullness (n=1). There were no differences in fitted T_1/2_ between those with late-onset symptoms vs not (p=0.9).

Peak severity of late-onset symptoms typically occurred once <25% food was retained in the stomach (**Figure 1B-C** and **Figure S4**). Two patients had multiple symptoms following the late-onset pattern, both peaking with <10% of food remaining in the stomach, and rising once <20% food was retained in the stomach (**Figure S5**). Among those with late-onset symptoms, the median % retained at time of the relative peak severity was 3.4% (IQR 1.5-15.7) vs 56.8% (IQR 32.0-78.9; p<0.001), confirming a close correspondence between the late-onset symptom profile and meal transition into the small intestine (**Figure 1A**). This was true irrespective of which symptom showed the late-onset pattern and the corresponding T_1/2_ (**Figure 1D**).

**Figure 1:**
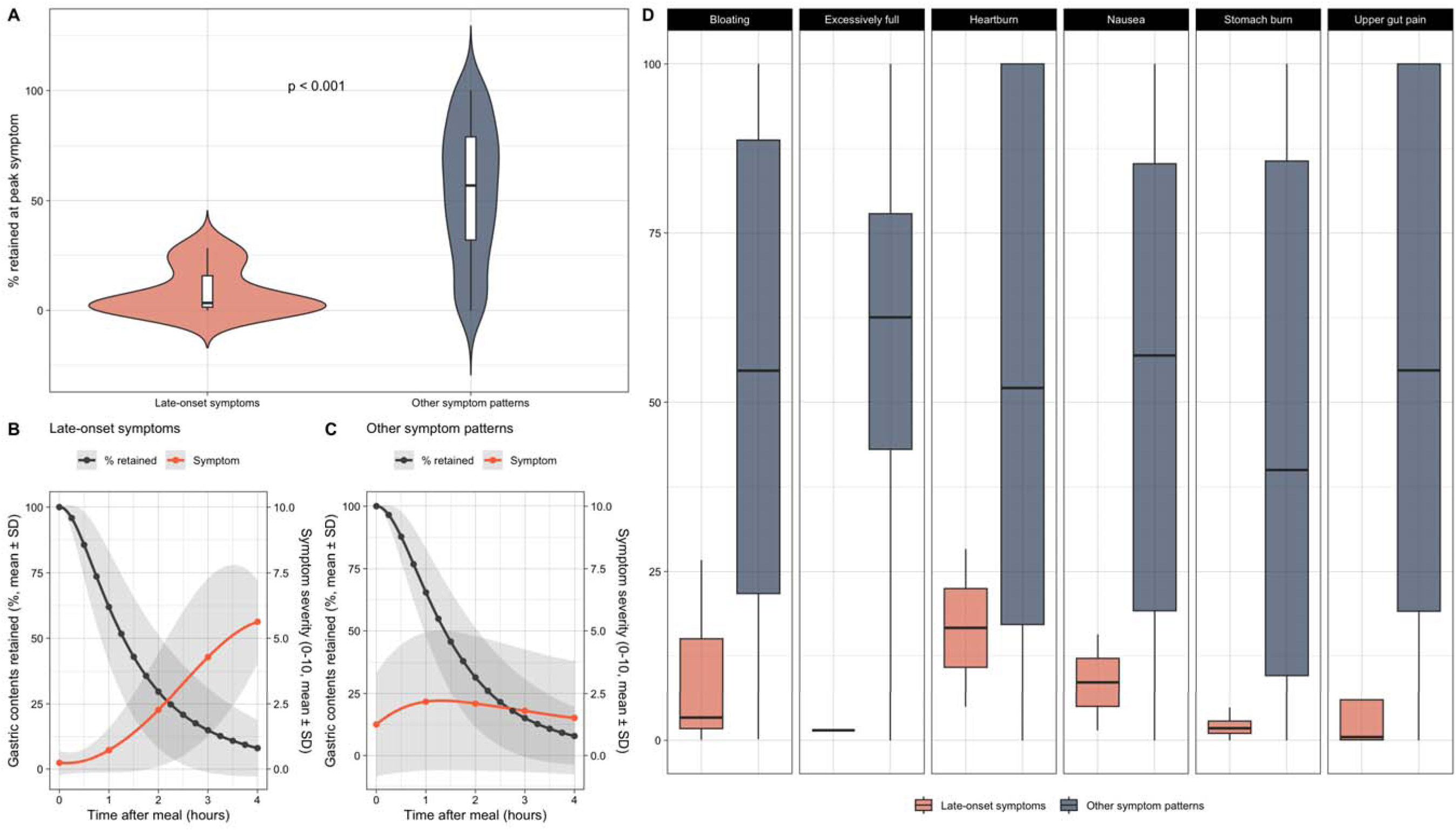
A) Box and violin plots of the % solid food retained in the stomach stratified by patients that have late-onset symptoms versus other symptom patterns and B-C) mean and standard deviation of % retained and symptom severity curves, stratified by late-onset symptom or other symptom pattern. D) Box plot of % solid food retained in the stomach by peak specific symptom severity.

When assessing the shape of alternative symptom curves, most profiles showed a meal-responsive pattern whereby symptoms worsened after the meal and returned to baseline towards the end of the test (**Figure 1B-C** and **Figure S7**). However, when stratified by the presence of late-onset symptoms, it was clear that any symptom could express a late-onset pattern, where symptom severity increases as more of the meal transits to the intestine. For example, in **Figure 2**, averaged symptom curves are visualised for those with late-onset symptoms vs other symptom profiles. This relationship was clearest for bloating, heartburn, nausea, and stomach burn, with upper gut pain typically showing more of a meal responsive pattern (**Figure 2**).

**Figure 2:**
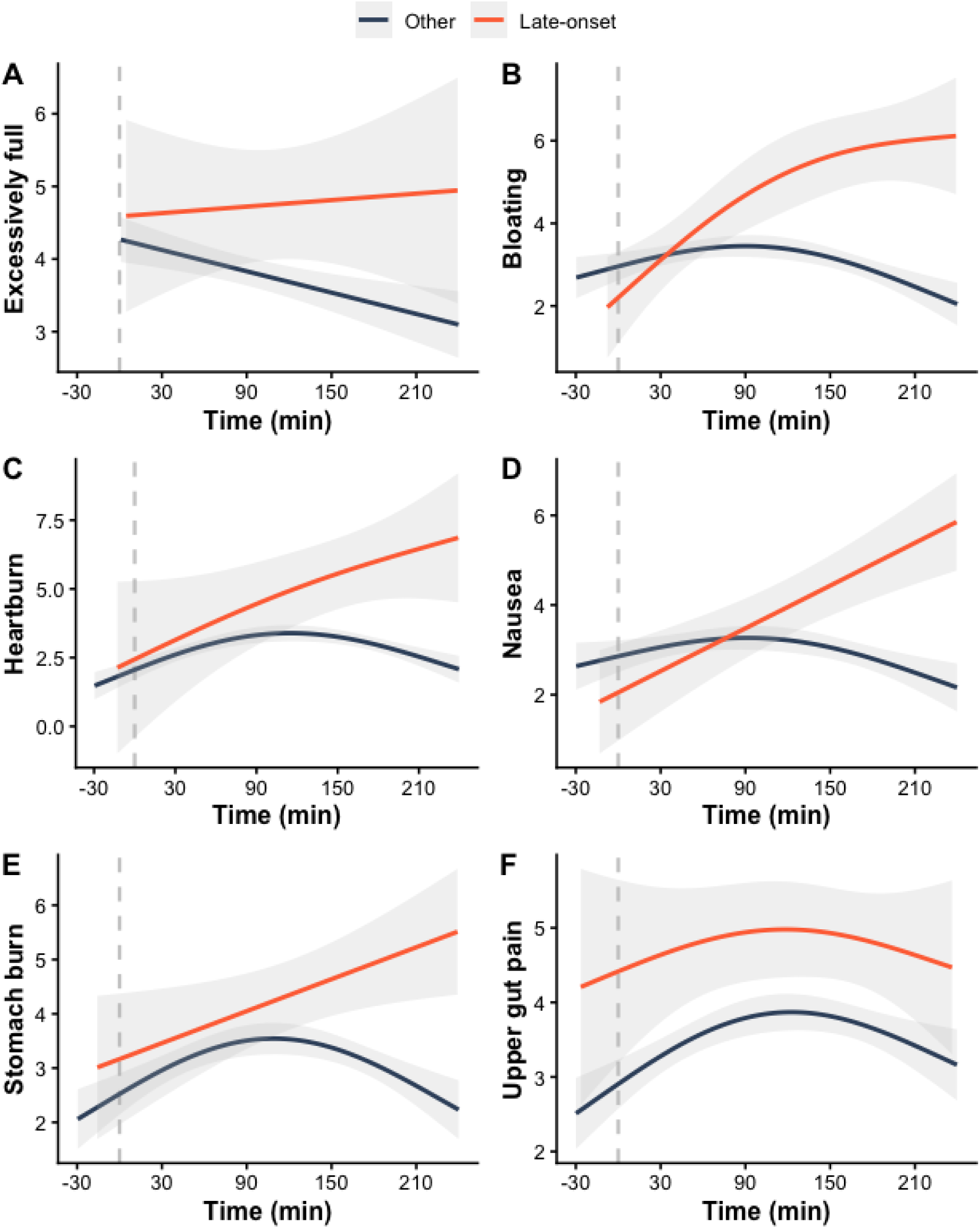
Generalised additive model plots of symptom severity curves stratified by those with at least one late-onset symptom vs Other. The dashed line represents mealtime. NB. Excessive fullness was not analysed preprandially during BSGM.

Gastric emptying rates were similar with or without the presence of late-onset symptoms (p=0.35; **Figure 1B-C**). There were also no differences in the rates of delayed gastric emptying or delayed meal responses (defined by meal response ratios >1) between patients with and without late-onset symptoms (p=0.52 and p=0.21 respectively; **Figure S8**).

## Discussion

This report demonstrates that late-onset symptoms occur when the majority of the meal is in the small intestine, validating that the Auckland Classification ‘Delayed Onset Symptoms’ Phenotype is strongly associated with intestinal symptom genesis. Extending previous work, we show that this pattern applies across the gastroduodenal symptom spectrum, such that the timing of the symptom localises its organ-level source more so than the specific symptom itself.^4^

Similar to the findings of Vanheel et al.,^4^ upper gut pain and stomach burn were most common symptoms that showed a late-onset pattern, suggesting that these symptoms generally can have a stronger association with small intestinal causes. Notably, however, when a late-onset pattern was present, bloating, heartburn, and nausea could all also manifest with increasing symptom severity as more of the meal transits to the small intestine.

Differentiating intestinal pathophysiologies is clinically important in chronic gastroduodenal disorders. Numerous such mechanisms are reported including duodenal eosinophilia, mucosal barrier dysfunction, neurohormonal responses, ileocolic transit, or gastrocolic reflexes are implicated in generating postprandial symptoms.^16,17^ It remains to be determined whether a specific pathophysiology dominates in this phenotype, but as recommended by the recent Consensus, investigation of the small intestine through breath testing, mucosal interrogation or manometry may be justified when late-onset symptoms are identified.

This study has several limitations. First, % retained data for GEBT was extrapolated through mathematical formulations based on ^13^C measurements; however, these are established techniques.^9,10^ Second, the interpretation offered does not exclude the possibility that other gastric, enteric nervous systems, or central causes of gastroduodenal symptoms could create a late-onset pattern and coinciding with the intestinal phase of digestion. Finally, as reported previously,^3,18^ the Delayed Onset Symptoms’ Phenotype and late-onset symptoms pattern is relatively rare in general, such that in a corpus of >150 simultaneous BSGM and gastric emptying tests, they only comprised 6.8% of patients.

In summary this paper confirms that the ‘Delayed Onset Symptoms’ Phenotype, characterised by symptoms arising late in the postprandial phase, robustly correlate with the transition of a test meal to the intestinal phase of digestion. These data therefore support the Auckland Classification consensus view that intestinal causes should be investigated when this phenotype is detected.

## Author contributions

CV conceived the study. CV, GS, and ND performed the analysis. IH and DF recruited the patients. JT and GO provided supervision. All authors contributed to manuscript drafting and review. All authors approved the manuscript for submission.

## Data Availability

All data produced in the present study are available upon reasonable request to the authors

## Supplementary Results

### Solid Gastric Emptying Scintigraphy Fit

**Table S1:**
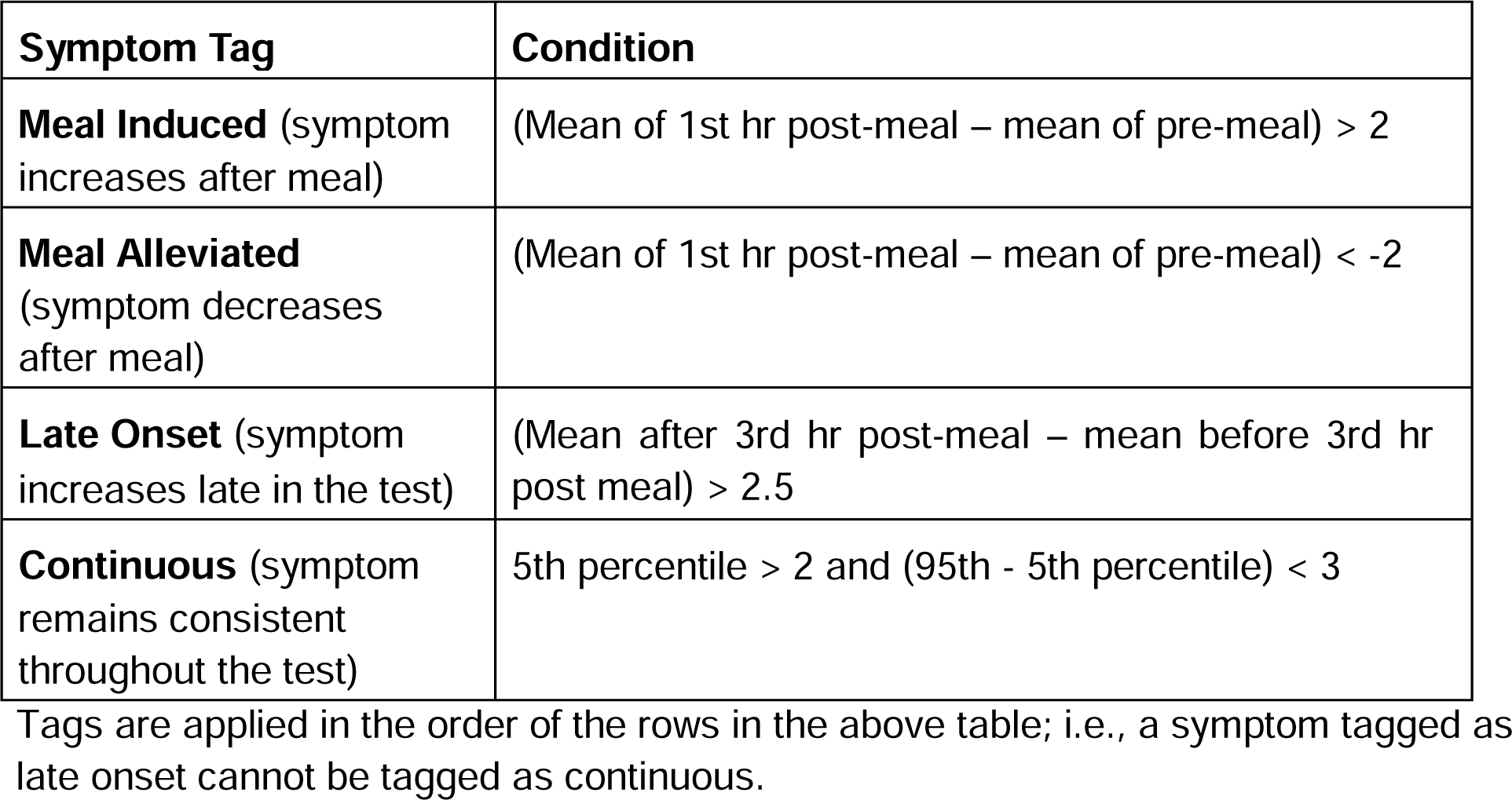
Symptom tags are calculated using interpolated symptom severity curves.

| **Symptom Tag** | **Condition** |
|---|---|
| **Meal Induced** (symptom increases after meal) | (Mean of 1st hr post-meal – mean of pre-meal) > 2 |
| **Meal Alleviated** (symptom decreases after meal) | (Mean of 1st hr post-meal – mean of pre-meal) < -2 |
| **Late Onset** (symptom increases late in the test) | (Mean after 3rd hr post-meal – mean before 3rd hr post meal) > 2.5 |
| **Continuous** (symptom remains consistent throughout the test) | 5th percentile > 2 and (95th - 5th percentile) < 3 |

Tags are applied in the order of the rows in the above table; i.e., a symptom tagged as late onset cannot be tagged as continuous.

**Figure S1:**
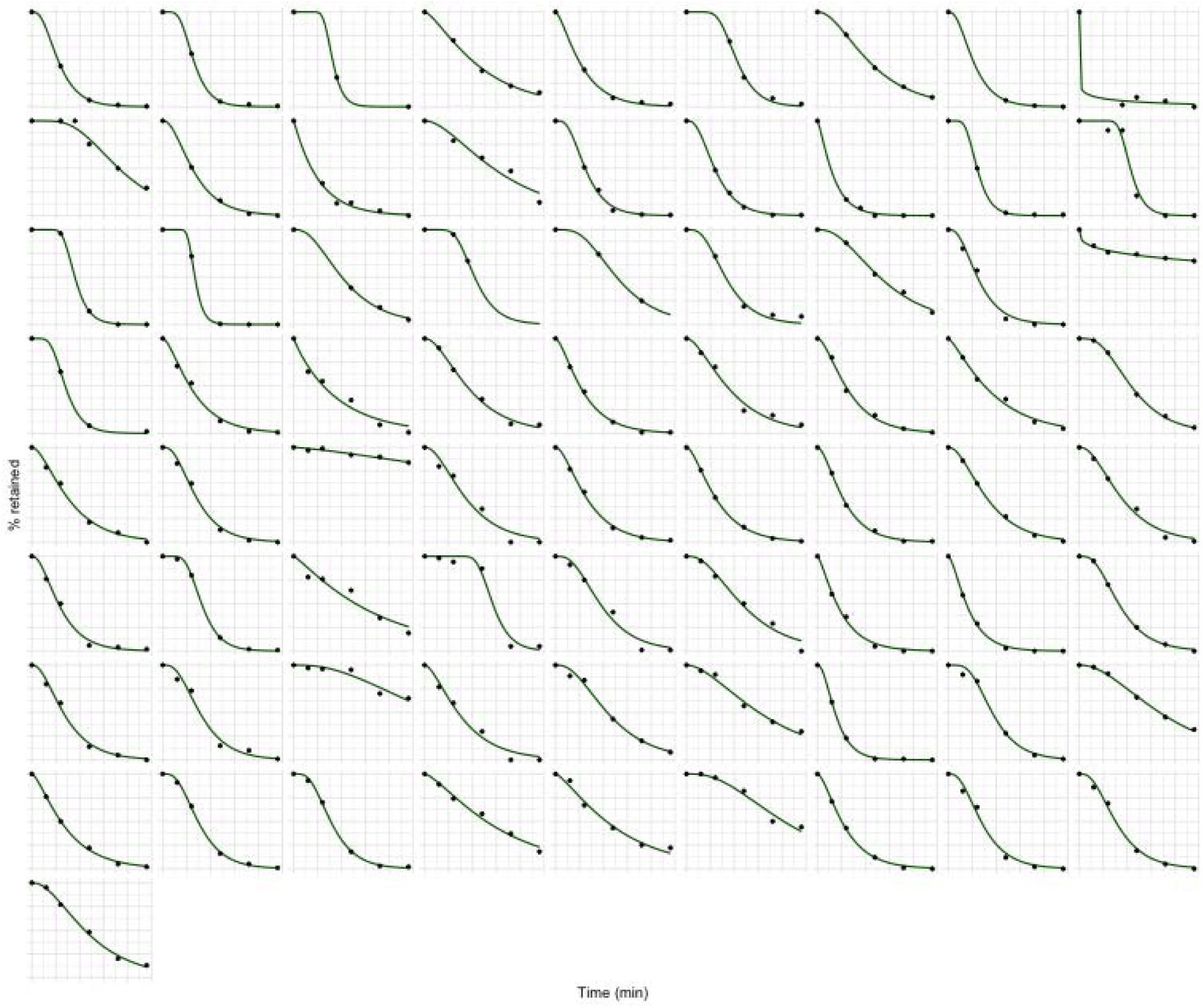
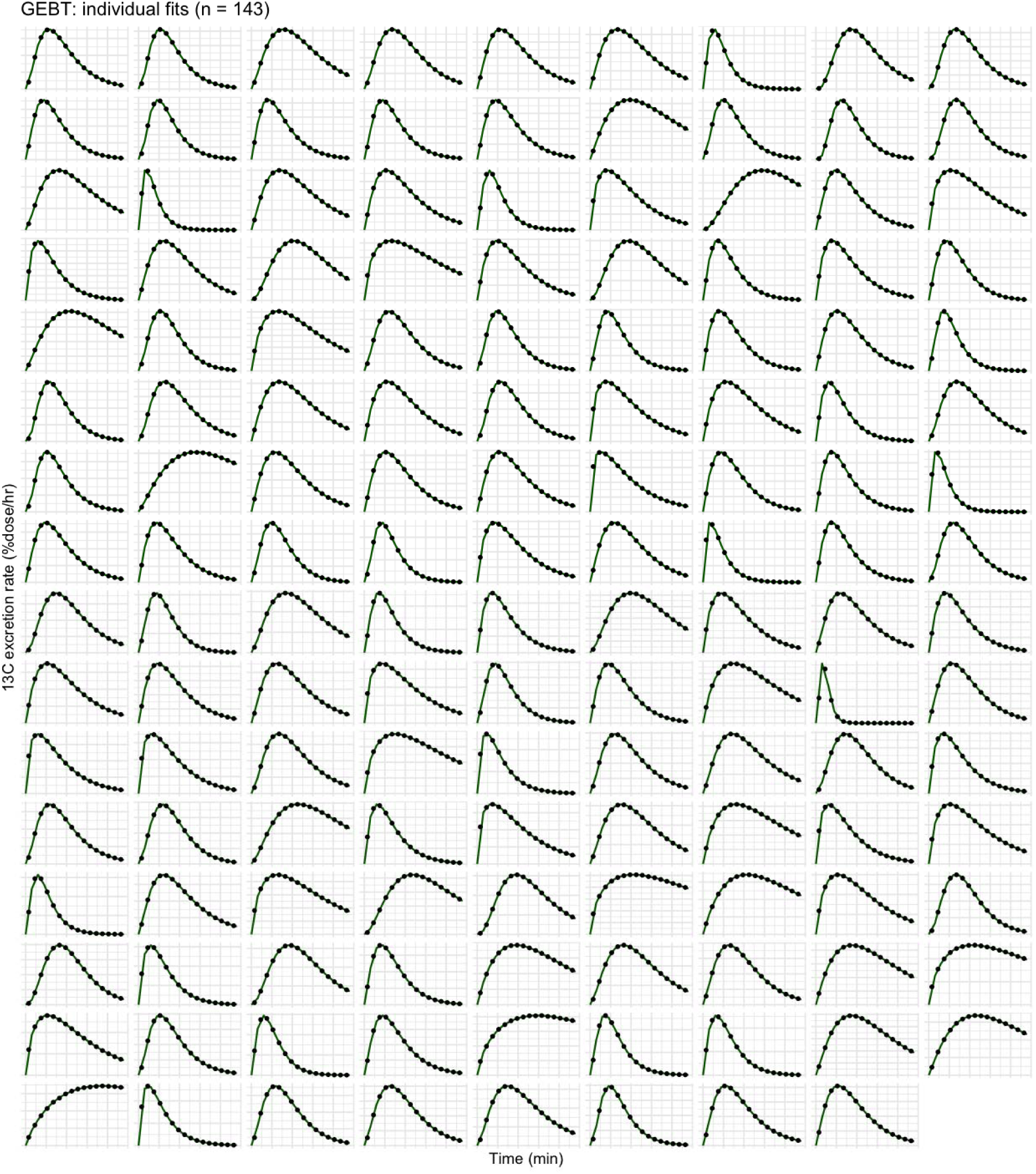
Siegel power-exponential fit vs manually abstracted percentage retained values from solid emptying gastric emptying scintigraphy (n=73)

**Figure S2:**
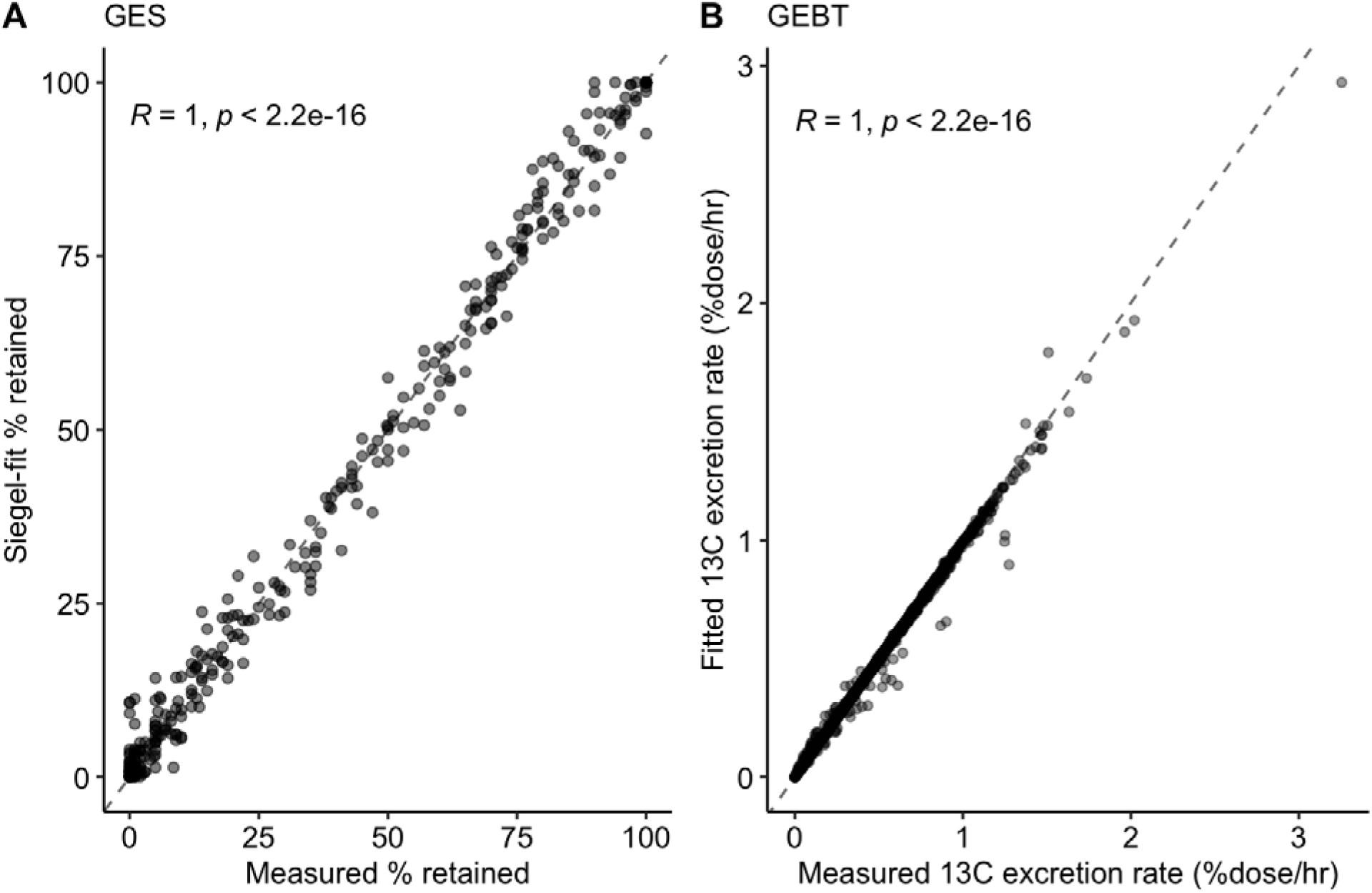
Measured vs fitted curve calibration at each time point for GES and GEBT tests.

**Figure S3:**
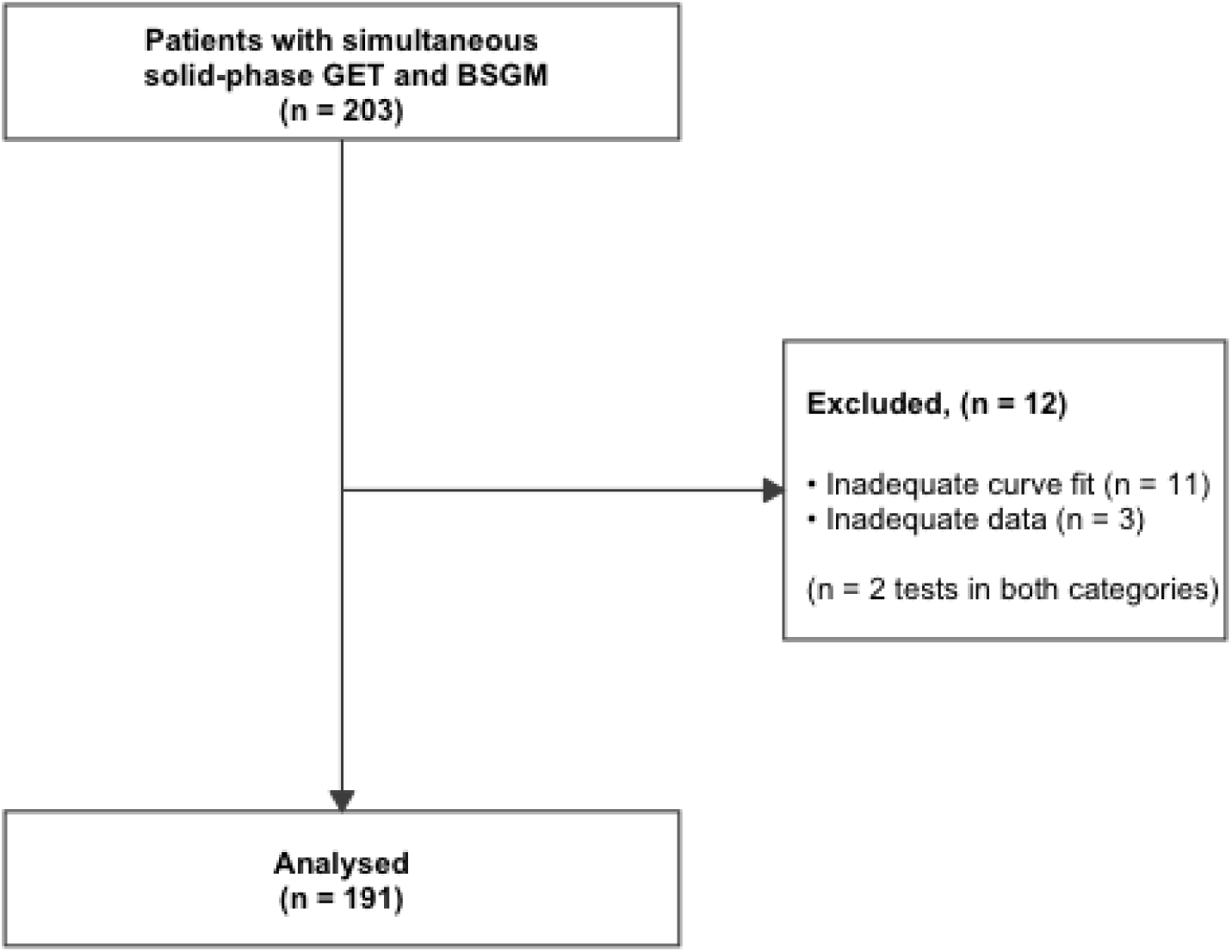
Cohort analysed with reasons for exclusion.

**Figure S4:**
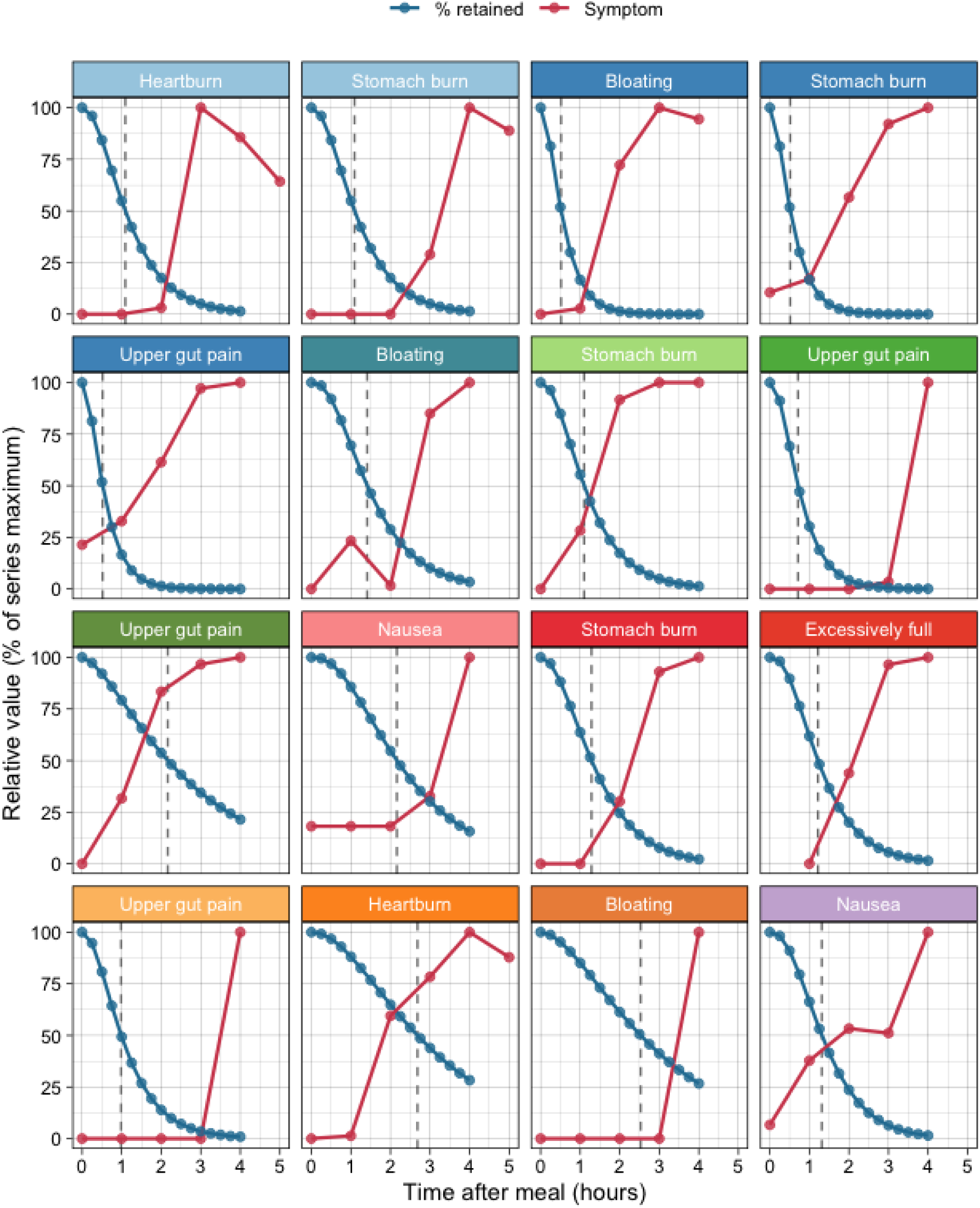
Symptom intensity relative to each individual’s maximum experienced symptom burden plotted alongside the % of food retained based on fitted gastric emptying data. Each independent patient is coloured uniquely.

**Figure S5:**
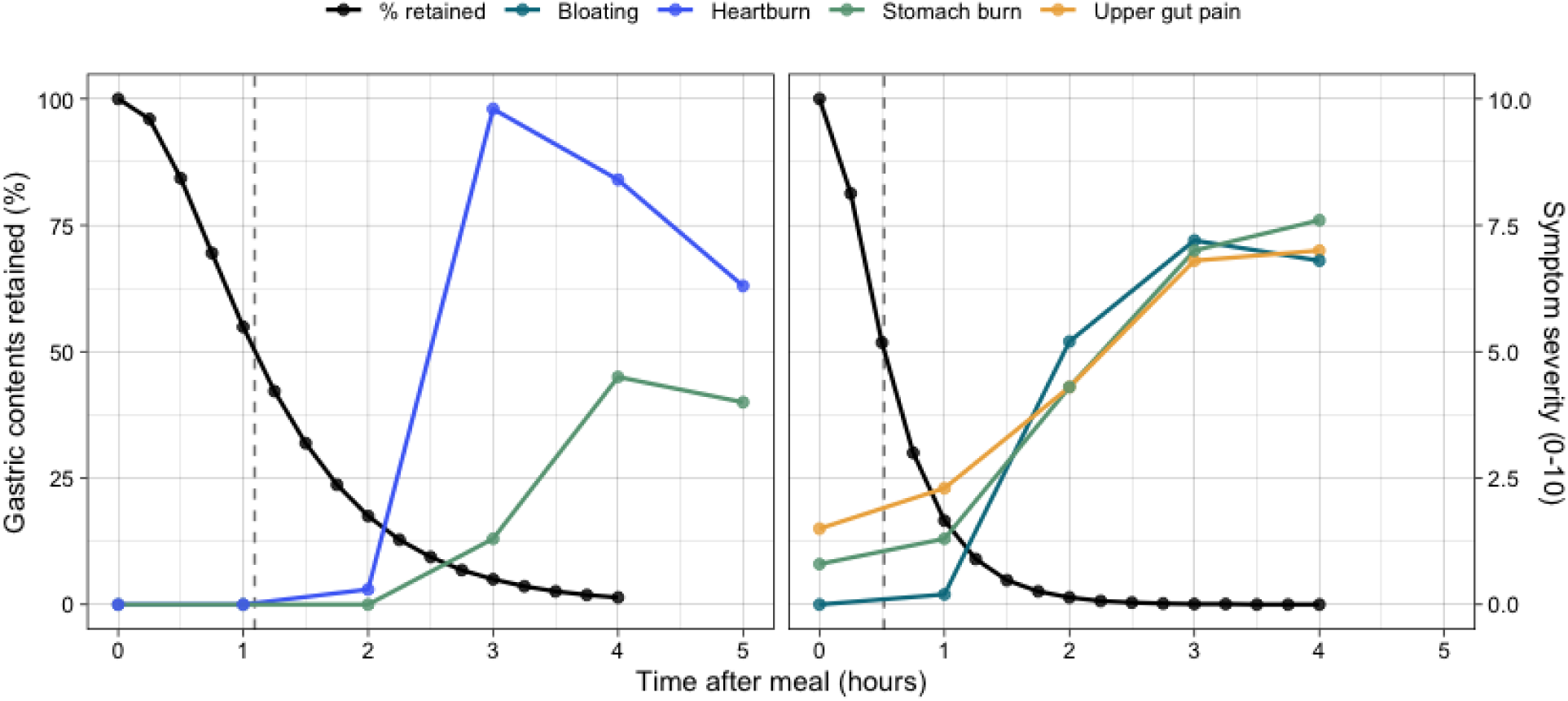
Two individuals with multiple late-onset symptoms.

**Figure S6:**
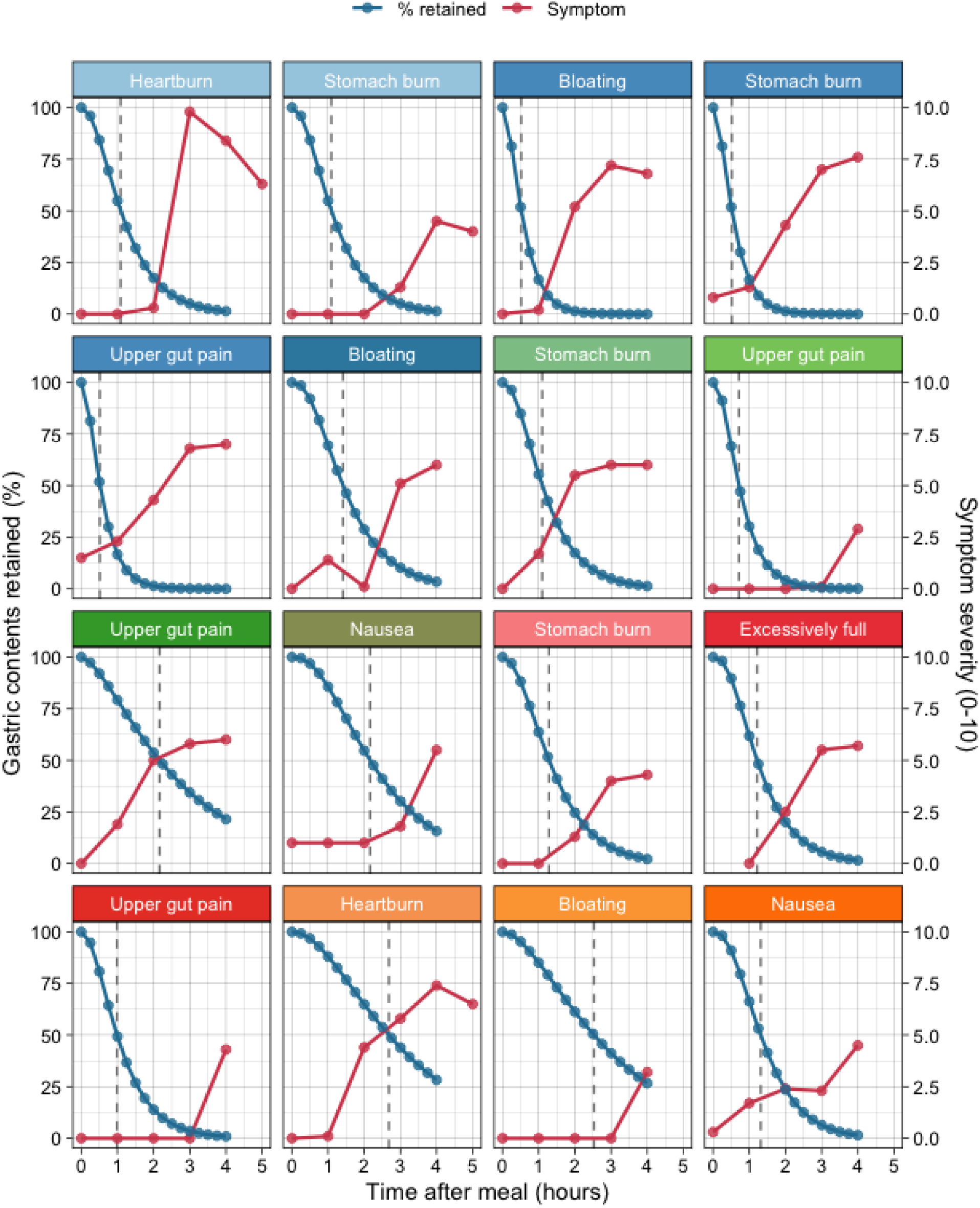
Symptom intensity plotted alongside the % of food retained based on fitted gastric emptying data. Each independent patient is coloured uniquely.

**Figure S7:**
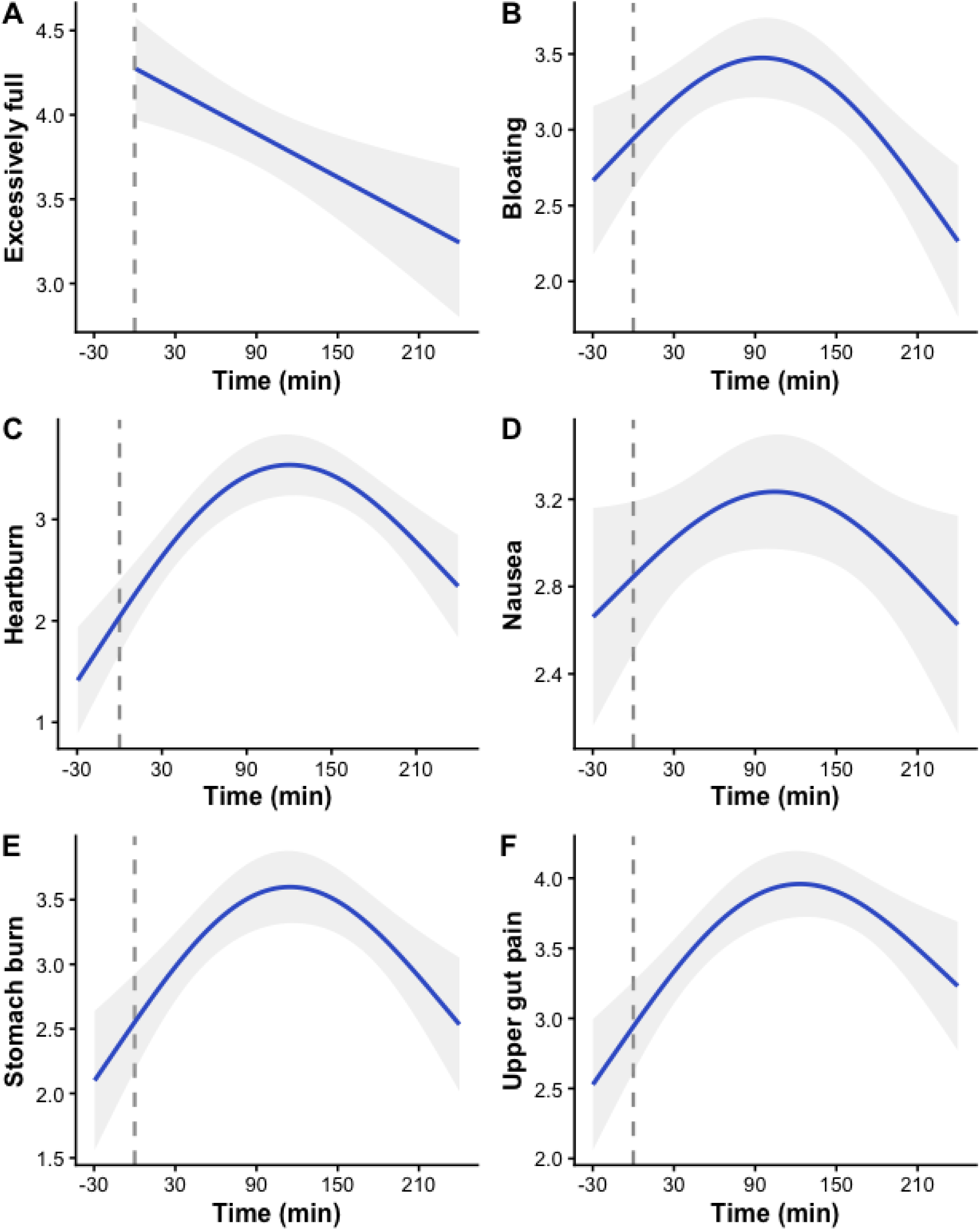
Generalised additive model plots of symptom severity curves of the overall cohort. The dashed line represents meal time. NB. Excessive fullness is not measured preprandially in BSGM testing.

**Figure S8:**
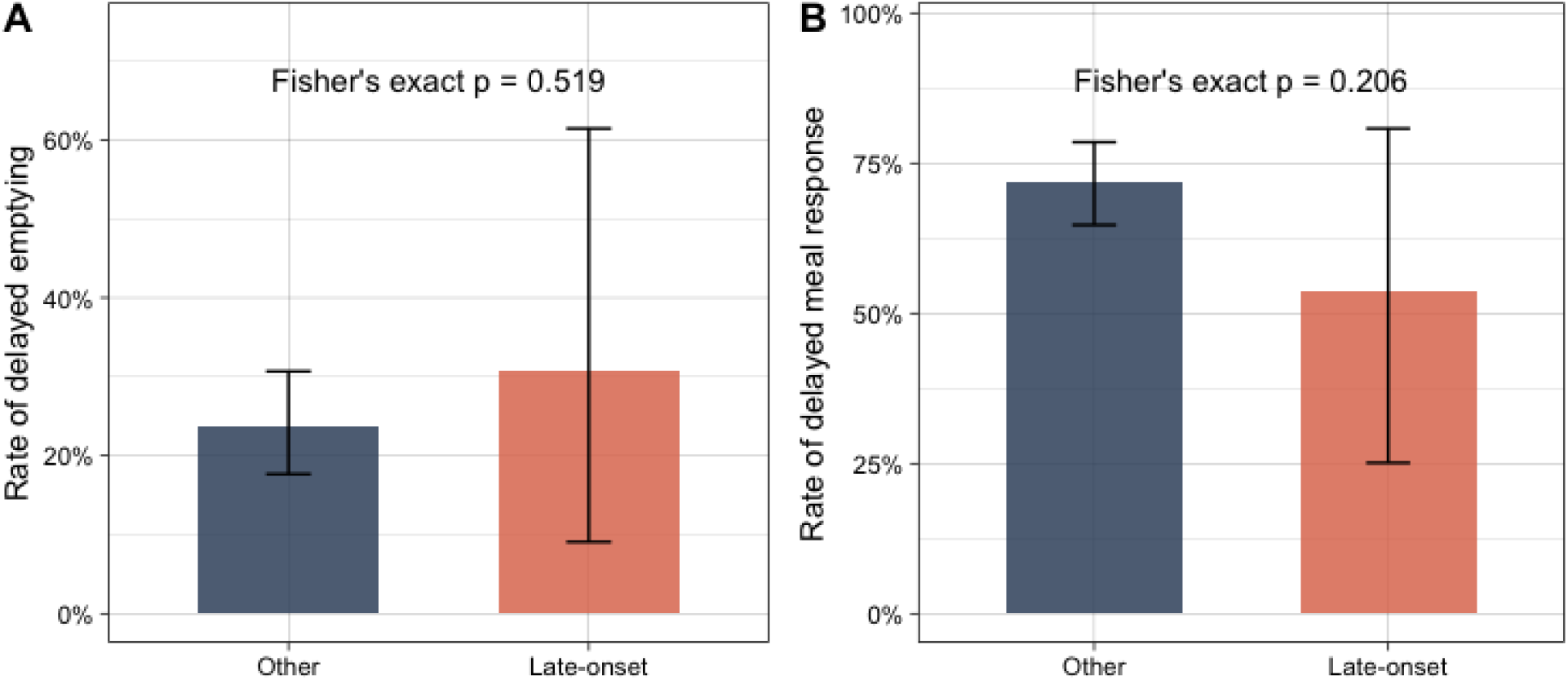
Difference in rates of delayed gastric emptying or delayed meal responses between individuals with late-onset symptoms vs not.

